# REACT-EV: A Knowledge Graph-Augmented Evidence Validation Framework for Real-World Drug Repurposing

**DOI:** 10.64898/2026.12.16.26370644

**Authors:** Jianing Liu, Seungyeon Lee, Xianhui Chen, Ping Zhang, Qing Wu

## Abstract

Real-world drug repurposing can generate large numbers of candidate drug-outcome associations, but these signals are difficult to interpret when validation evidence is fragmented across claims analyses, drug taxonomies, observational studies, clinical outcomes, and literature-derived effect estimates. We present REACT-EV (Real-world Emulated Clinical Trials-Evidence Validation), a knowledge graph-augmented evidence validation framework that links high-throughput target trial emulation results with drug-class structure, AI-assisted literature extraction, PICO (Population, Intervention, Comparator, Outcome) elements, effect estimates, and evidence provenance. The framework represents each candidate signal as a typed graph object and supports class-level scoring and aggregation, evidence concordance assessment, transparent prioritization for external validation, and graph diagnostics based on node and edge counts. We demonstrate the framework using osteoporosis-related fracture prevention in MarketScan Medicare Supplemental claims data from 2016 to 2022. REACT-EV screened 1,222 prescribed drugs, retained 238 with adequate sample size, identified 48 achieving post-weighting balance, and found 18 statistically significant fracture-related signals after over-the-counter exclusion and false-discovery-rate (FDR) correction. Angiotensin receptor blockers (ARBs) formed a coherent protective class-level signal involving losartan, valsartan, and irbesartan. The expanded significant-candidate Evidence KG contained 12 node types, 15 edge types, 81 unique nodes, and approximately 178 typed edges/triples. AI-assisted acquisition mapped external observational studies into the graph through human-verified PICO and effect-estimate records. Random-effects synthesis of ARB-fracture studies supported the graph-derived hypothesis, with a pooled relative risk (RR) of approximately 0.84. The case study illustrates how knowledge graphs can organize fragmented biomedical evidence and make drug repurposing validation more auditable, interpretable, and reusable.

## I. Introduction

Drug repurposing seeks new therapeutic uses for existing medications and can accelerate hypothesis generation because approved drugs have known pharmacologic and safety profiles [1]. Large real-world healthcare databases provide a scalable substrate for this task by capturing longitudinal diagnoses, procedures, prescriptions, and outcomes in routine care. However, high-throughput real-world screening often produces a long list of associations rather than an interpretable body of evidence. Candidate signals may be confounded, sensitive to comparator choice, or difficult to reconcile with external literature.

A central challenge is evidence fragmentation. A single repurposing hypothesis may require information from drug ingredients, drug classes, outcomes, target populations, comparator definitions, target-trial emulations, systematic reviews, and study-level effect estimates. These pieces of knowledge are usually stored in separate tables, articles, or analytic outputs. Without an explicit representation layer, the path from a statistical signal to a validated repurposing hypothesis is difficult to audit or reuse.

Knowledge graphs provide a natural representation for this problem because they encode typed entities and relationships while preserving provenance and context [2], [3]. In biomedical evidence validation, graph nodes can represent drugs, drug classes, outcomes, cohorts, studies, PICO (Population, Intervention, Comparator, Outcome) elements, and effect estimates, while graph edges can represent belongs-to, evaluated-in, reports-effect, supports-signal, or conflicts-with-signal relationships.

We propose REACT-EV, a knowledge graph-augmented framework for real-world drug repurposing and evidence validation. Compared with a conventional pipeline, REACT-EV does not stop at signal ranking. It converts discovery results and external literature evidence into a structured evidence knowledge graph (Evidence KG), enabling class-level signal aggregation, human-in-the-loop evidence acquisition, and graph-based validation of candidate hypotheses.

This paper makes three contributions: (1) an Evidence KG schema for representing fragmented drug repurposing evidence from real-world data and literature; (2) a graph-based validation workflow that links target trial emulation outputs with drug-class structure, PICO elements, effect estimates, and provenance; and (3) an osteoporosis fracture case study with graph diagnostics showing how ARBs are prioritized as a protective class-level hypothesis and externally supported through human-verified literature evidence synthesis.

## II. Background and Related Work

### A. Real-world evidence and target trial emulation

Real-world data (RWD) mining for drug repurposing uses observational databases to detect medication-outcome patterns that may not be visible in smaller prospective studies. Because treatment is not randomized, design choices are essential. Target trial emulation specifies eligibility, treatment strategies, time zero, follow-up, outcomes, and causal contrasts before analysis [4]. New-user active-comparator designs reduce prevalent-user bias and confounding by indication by comparing patients initiating clinically plausible alternatives [5]. Propensity-score weighting can then adjust measured baseline differences, and false discovery rate (FDR) procedures can control multiplicity in high-throughput screens [6], [7].

### B. Knowledge graphs for fragmented evidence

Knowledge graphs are increasingly used to organize heterogeneous information, support data integration, and make relationships explicit for downstream reasoning [2], [3]. For drug repurposing, a graph representation is particularly useful because a hypothesis is not a single number. It is a linked object involving a drug, a drug class, an indication, an outcome, one or more analytic designs, and external sources of evidence. REACT-EV adapts this idea to evidence validation: the graph does not replace causal analysis or systematic review, but provides a reusable representation that connects them. Compared with general-purpose biomedical knowledge graphs that integrate curated drug-gene-disease relationships for hypothesis generation, such as Hetionet [8] and the Drug Repurposing Knowledge Graph (DRKG) [9], REACT-EV is not a static knowledge base to be mined; it is a per-pipeline representation layer that ingests the outputs of one high-throughput real-world screening run together with drug-class structure and externally synthesized literature evidence, and preserves the provenance connecting each. It is likewise distinct from conventional pharmacovigilance signal-detection pipelines, which typically rank candidate drug-outcome associations by a disproportionality or effect-size statistic but do not represent class membership, external study concordance, or evidence provenance as an explicit, queryable structure. REACT-EV’s contribution is therefore not a new drug-outcome knowledge base but a lightweight, reusable schema and workflow that converts a screening run’s outputs, class semantics, and literature synthesis into an auditable graph object, filling a representation gap that neither general-purpose biomedical knowledge graphs nor ranked-list pharmacovigilance pipelines currently address.

### C. AI-assisted evidence acquisition

Systematic reviews and meta-analyses provide an important external validation layer, but screening and extraction are labor-intensive. In REACT-EV, artificial intelligence (AI) support is provided by a large language model (OpenAI GPT-4o) used for knowledge acquisition rather than autonomous evidence adjudication. The module assists title and abstract triage, structured extraction of PICO elements, and preliminary extraction of effect estimates. Human reviewers verify all AI-generated outputs against source articles, consistent with the need for transparent reporting in evidence synthesis [10], [11].

## III. REACT-EV Evidence Knowledge Graph

### A. Overview

REACT-EV consists of three linked layers. The discovery layer screens candidate drugs using target trial emulation in real-world claims data. The semantic layer maps drug-level signals to pharmacologic classes and clinical outcomes. The evidence layer uses AI-assisted extraction and human verification to map external studies into structured PICO and effect-estimate records. The resulting Evidence KG supports graph queries such as: Which drug-class signals are coherent across member drugs? Which external studies evaluate the same class-outcome relationship? Are literature effect directions concordant with the real-world signal? Fig. 1 summarizes this three-layer architecture.

**Fig. 1.**
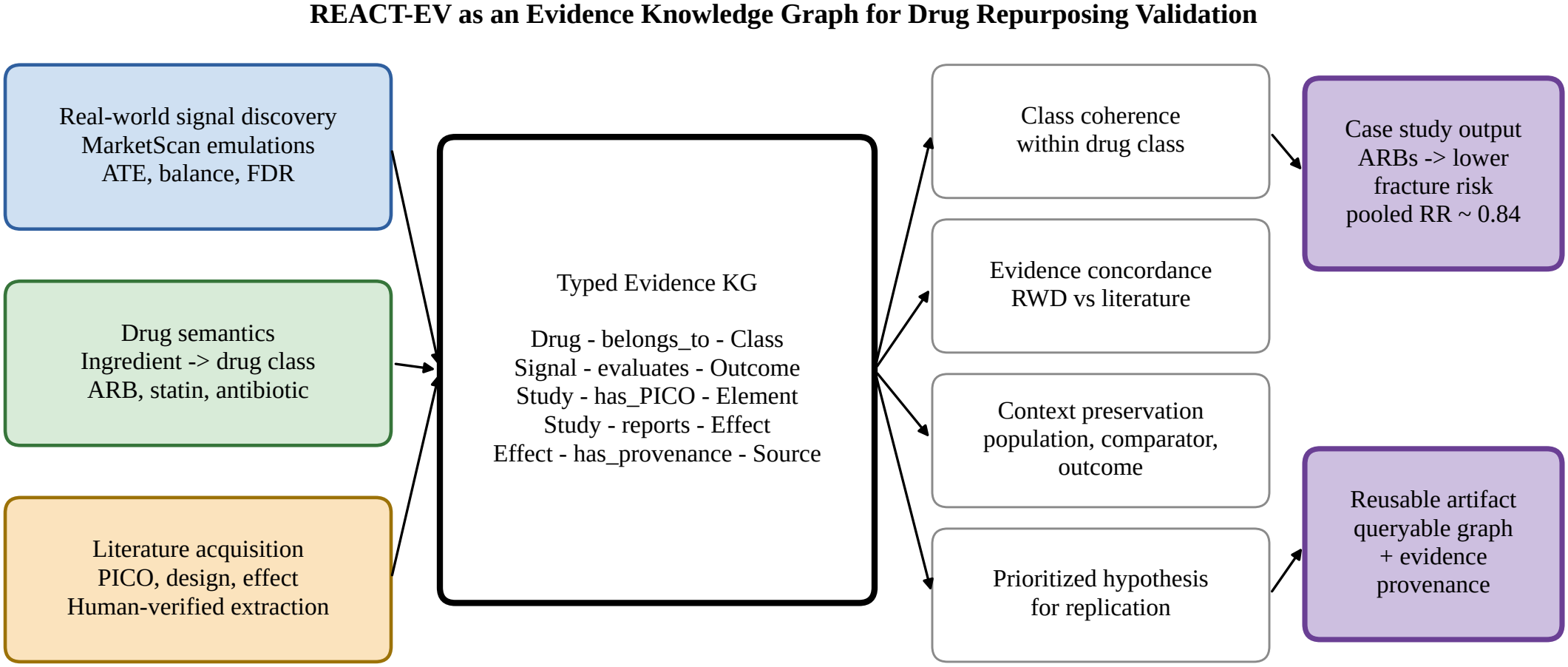
REACT-EV represents real-world screening results, drug semantics, and AI-assisted literature extraction as an Evidence Knowledge Graph for graph-based validation of drug repurposing hypotheses.

### B. Graph schema and provenance

We define the Evidence KG as *G* = (*V, E, A, P* ), where *V* is a set of typed nodes, *E* is a set of typed edges, *A* stores node and edge attributes, and *P* stores provenance. Provenance includes the source database, search database, article identifier, extraction field, human verification status, and analytic choice. This structure separates the statistical evidence for a signal from the source and assumptions used to generate it.

Table I summarizes the node types used for graph instantiation and the conservative counting strategy used for the expanded significant-candidate Evidence KG. Edge types included belongs_to, evaluates_outcome, derived_from, has_population, has_intervention, has_comparator, has_outcome, has_study_design, has_region, reports_effect, has_estimate_value, supports_signal, conflicts_with_signal, contributes_to_synthesis, and has_provenance.

**TABLE I.** Node Types and Conservative Counts in the REACT-EV Evidence KG.

| **Node type** | **Count** | **Counting rule and examples** |
|---|---|---|
| Drug | 18 | Significant REACT candidates after FDR correction; e.g., losartan, valsartan, irbesartan, pravastatin, tramadol. |
| Drug class / class hypothesis | 1 | Class-level hypothesis used for external validation; ARBs. |
| Outcome | 3 | Fracture outcomes: all/osteoporotic fracture, hip fracture, nonvertebral fracture. |
| RWD drug-outcome signal | 18 | One ATE/FDR signal node for each significant REACT drug. |
| RWD data source / cohort | 2 | MarketScan Medicare Supplemental (MDCR) and osteoporosis cohort aged ≥65 years. |
| Literature study | 12 | Included observational studies in the ARB-fracture meta-analysis. |
| Study-level effect estimate | 13 | Relative effect estimates; Holloway-Kew 2022 contributes sex-stratified estimates. |
| Study design | 2 | Retrospective cohort and prospective cohort. |
| Region | 4 | North America, Asia, Europe, and Australia. |
| Comparator | 2 | Nonusers and other antihypertensive users. |
| Evidence synthesis result | 5 | Primary pooled RR, subgroup estimates, heterogeneity, trim-and-fill, and Egger test. |
| Biological rationale | 1 | Renin-angiotensin-aldosterone system (RAAS) and bone metabolism pathway supporting plausibility. |

Abbreviations: ARB = angiotensin receptor blocker; ATE = average treatment effect; FDR = false discovery rate; MDCR = MarketScan Medicare Supplemental; PICO = Population, Intervention, Comparator, Outcome; RAAS = renin-angiotensin-aldosterone system; RR = relative risk; RWD = real-world data.

### C. Graph-based evidence validation

For a drug class *c* and outcome *o*, REACT-EV records significant member-drug signals and external study estimates as graph neighborhoods around the class-outcome pair. Class coherence is defined as the proportion of significant member-drug signals pointing in the same direction. Literature concordance is defined as the proportion of external effect estimates whose direction agrees with the class-level signal. Both measures are computed only over member-drug signals that reached statistical significance after FDR correction; drugs that were tested but did not reach significance are not yet represented in the coherence calculation, and per-estimate uncertainty (e.g., confidence interval width) is not currently weighted. Incorporating nonsignificant class members and effect-size uncertainty into a probabilistic coherence measure is a direction for future work. The validation score is used as a transparent ranking aid rather than as proof of efficacy:

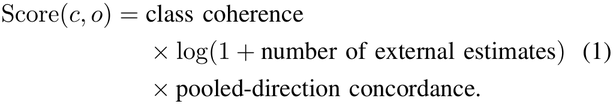

In the angiotensin receptor blocker (ARB) and fracture case, class coherence was 1.0 for the three significant ARB member-drug signals, the external evidence layer contained 13 study-level estimates, and the pooled-direction concordance was protective; therefore, the ARB-fracture pair received a high validation profile.

We use the term class-level scoring rather than graph reasoning to describe this step: (1) is a transparent weighted aggregation over graph-derived features, not a logical inference, path-based reasoning, or knowledge-graph-embedding procedure. This formulation deliberately favors interpretable graph-derived features over a black-box score. Additional attributes such as risk of bias, confidence interval width, heterogeneity, dose-response evidence, or negative controls can be added as edge attributes in later versions.

### D. Human-in-the-loop knowledge acquisition

The GPT-4o-based extraction module produces candidate records for title and abstract triage, PICO extraction, and effect-size extraction. Each output is converted into graph-ready fields but remains provisional until checked by a human reviewer. No article is excluded solely on the basis of an AI recommendation. This design treats AI as a scalable extraction assistant while preserving human responsibility for eligibility, effect selection, and interpretation.

## IV. Case Study: ARBs and Fracture Risk

### A. Discovery cohort and candidate screening

The discovery stage used MarketScan Medicare Supplemental claims data from 2016 to 2022 [12]. The cohort included adults aged 65 years or older with osteoporosis identified using International Classification of Diseases, Tenth Revision, Clinical Modification (ICD-10-CM) diagnosis codes. Patients were required to have at least 12 months of baseline enrollment and two years of follow-up. The outcome was incident osteoporotic fracture, defined using diagnosis-code-based claims algorithms [13].

REACT-EV identified 1,222 prescribed drugs in the osteoporosis cohort. Drugs with fewer than 200 treated patients were excluded, leaving 238 candidate drugs for emulated trial analysis. After inverse-probability-of-treatment weighting and balance diagnostics, 48 drugs achieved adequate covariate balance. After excluding over-the-counter medications, 39 drugs remained, of which 18 were statistically significant after false-discovery-rate correction.

### B. Class-level signal formation

Among the protective signals, ARBs formed a pharmacologically coherent class-level neighborhood. Losartan, valsartan, and irbesartan were each associated with reduced fracture risk. Losartan and valsartan had mean average treatment effects of approximately −0.024, and irbesartan showed a smaller protective estimate. In the Evidence KG, these drug-level signals connect to a shared ARB class node and an osteoporotic fracture outcome node, allowing the class-level hypothesis to be evaluated as a graph object rather than as isolated drug-specific associations. Table II summarizes how each evidence component of the ARB-fracture hypothesis is represented in the graph and the result observed for it.

**TABLE II.** ARB-Fracture Evidence Profile After Graph-Based Validation.

| **Evidence component** | **Graph representation** | **Observed result** |
|---|---|---|
| RWD discovery | Drug → emulation → outcome | 1,222 drugs screened; 18 significant signals |
| Class coherence | Drug → belongs_to → ARB | Losartan, valsartan, and irbesartan protective |
| External evidence | Study → PICO/effect → ARB-fracture pair | 12 studies; 13 study-level effect estimates; human-verified extraction |
| Validation output | Evidence → supports_signal → hypothesis | Pooled RR approximately 0.84 for ARBs and fracture risk |

### C. AI-assisted literature acquisition

After ARBs were prioritized, searches were conducted in PubMed, Scopus, Embase, and Web of Science through December 2025. The GPT-4o-based module structured candidate studies into graph records containing population, intervention, comparator, outcome, study design, sample size, follow-up, effect measure, point estimate, and confidence interval. Human reviewers verified eligibility and extraction decisions against the source articles. Comparing GPT-4o’s initial outputs with the final human-verified records, the model’s initial extractions agreed with the human-verified values for 95 of 104 PICO fields (91.3%) and 38 of 39 effect-estimate fields (97.4%); the remaining fields were corrected during human review. The final evidence set included 12 observational studies and 13 study-level effect estimates with human-verified extraction. The included evidence covered diverse geographic regions, comparator definitions, and fracture outcomes, making random-effects modeling appropriate for synthesis.

### D. Meta-analytic support

The meta-analysis incorporated 12 observational studies evaluating ARBs or renin-angiotensin-aldosterone system (RAAS) inhibitors and fracture outcomes, yielding 13 study-level effect estimates across multiple populations and study designs [14]–[25]. The primary random-effects meta-analysis showed a protective association between ARB use and fracture risk. The pooled relative risk (RR) was approximately 0.84, corresponding to about 16% lower fracture risk among ARB users. Sensitivity analyses including hip-fracture-only and nonvertebral-fracture-only studies yielded protective estimates of similar magnitude. Publication-bias assessment did not materially change the result, although heterogeneity remained. In the Evidence KG, this heterogeneity is represented as contextual attributes rather than hidden within a single pooled estimate. Fig. 2 shows the forest plot of study-level and pooled estimates.

**Fig. 2.**
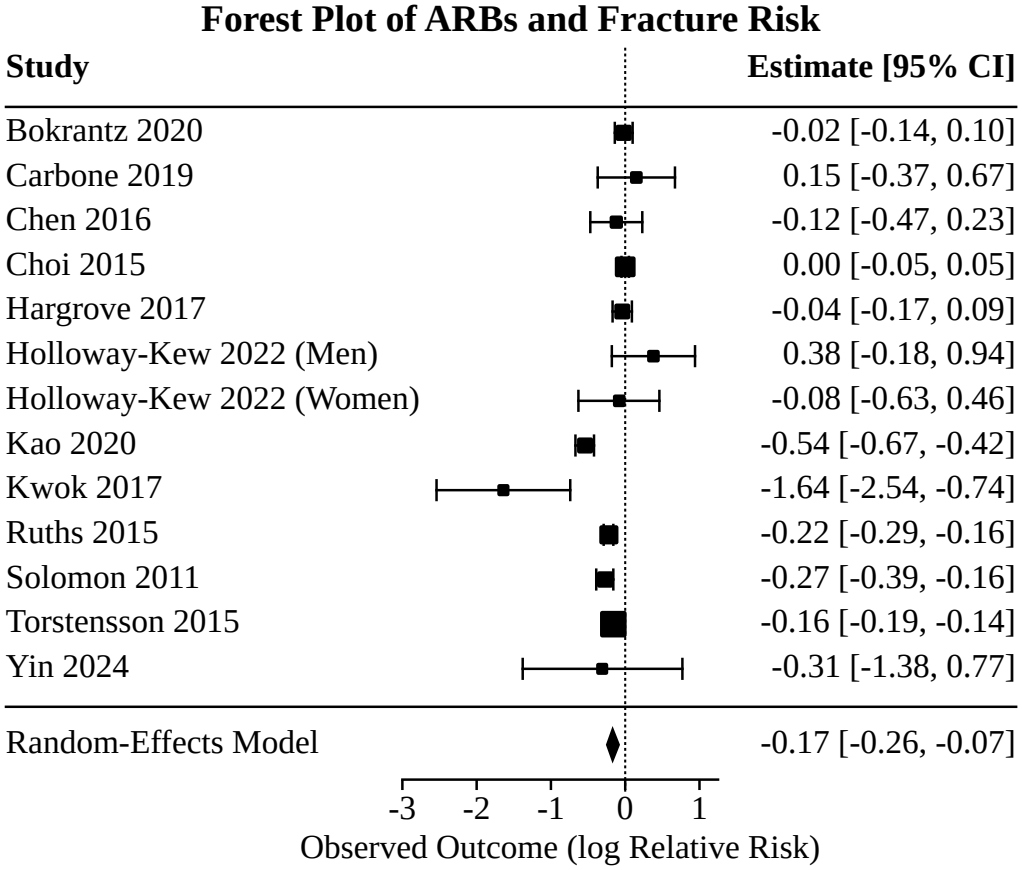
Human-verified external evidence synthesis for ARBs and fracture risk. The pooled random-effects estimate supports the graph-derived protective hypothesis, but individual estimates vary across populations and designs. CI = confidence interval.

## V. Evaluation and Graph Diagnostics

We evaluated the instantiated prototype Evidence KG by summarizing graph size, schema coverage, and query-level utility. KG size was calculated by counting each unique entity or evidence unit once as a node and each typed relationship once as an edge/triple. Table III reports the core ARB-fracture validation subgraph and the expanded significant-candidate Evidence KG used for the main reporting in this paper.

**TABLE III.** KG Size Summary for the REACT-EV Evidence Graph.

|  | **Distinct types** |  | **Instances** |  |
| **KG scope** | **Node** | **Edge** | **Nodes** | **Edges** |
|---|---|---|---|---|
| Core ARB-fracture validation subgraph | 12 | 15 | 51 | ≈118 |
| Expanded significant-candidate Evidence KG | 12 | 15 | 81 | ≈178 |

Edge instances are counted as typed edges (triples).

We report the expanded significant-candidate Evidence KG as the primary graph size because it retains all 18 significant REACT drug signals and links the ARB class signal to external literature evidence. The full screening universe of 1,222 drugs can be represented in a larger graph only if all screened candidates are instantiated as queryable nodes.

The instantiated graph covers the analytic objects needed to reconstruct the ARB-fracture validation pathway: drug-level signals, class membership, fracture outcome definitions, literature studies, PICO fields, study-level effect estimates, pooled evidence, and source provenance. These typed nodes and edges allow reviewers to query which ARB member drugs support the class signal, which external studies evaluate the same class-outcome relationship, whether the literature direction agrees with the RWD signal, and which PICO elements explain heterogeneity across studies.

## VI. Discussion

The REACT-EV contribution is not simply that ARBs may be associated with lower fracture risk. The methodological contribution is an evidence representation framework that turns a high-throughput real-world data mining output into a graph of linked, auditable, and reusable evidence. This addresses a common weakness in applied drug repurposing studies: candidate associations are often reported as ranked tables without a formal path for integrating drug-class structure and external validation evidence.

The Evidence KG provides several advantages. First, it makes the unit of validation explicit. A signal can be represented at the drug level, the class level, or the class-outcome level, each with its own provenance. Second, it supports transparent evidence fusion by linking RWD estimates, PICO elements, and literature-derived effect estimates. Third, it exposes disagreement: studies with different comparators, populations, or outcome definitions can be connected to the same hypothesis while retaining their contextual attributes. Fourth, it creates a foundation for downstream graph queries, evidence dashboards, and graph retrieval-augmented generation systems.

The ARB case study illustrates why a graph representation is useful. A single protective drug-outcome association may reflect residual confounding or prescribing patterns. However, a class-level neighborhood in which several related drugs point in the same direction and external studies provide concordant evidence is a stronger candidate for replication and mechanistic investigation. The graph does not establish causality by itself, but it makes the evidentiary chain inspectable.

This study has limitations. Claims data lack bone mineral density, frailty measures, laboratory values, imaging results, lifestyle factors, and over-the-counter medication use. Residual confounding may remain despite active-comparator designs and weighting. Beyond the preliminary agreement rate reported in Section IV.C, the GPT-4o-based extraction module requires systematic evaluation at larger scale, including screening recall, reviewer time saved, and structured error analysis across additional therapeutic areas. The current case study focuses on one prioritized drug class and one outcome; future work should validate the graph schema across additional therapeutic classes, outcomes, and data sources.

## VII. Conclusion

REACT-EV is an evidence knowledge graph framework for validating real-world drug repurposing signals. By linking target trial emulation outputs, drug-class semantics, human-verified AI-assisted literature extraction, PICO elements, effect estimates, and provenance, the framework organizes fragmented biomedical evidence into a graph that supports interpretable validation. In an osteoporosis fracture case study, REACT-EV prioritized ARBs as a protective class-level hypothesis and connected the signal to external literature evidence. This graph-centered representation makes the work better aligned with knowledge graph research and applied healthcare knowledge discovery.

## Data Availability

The MarketScan Medicare Supplemental claims data used in this study are proprietary and licensed from Merative. Patient-level data cannot be publicly shared due to contractual data use restrictions. Summary findings and aggregated results are presented in the manuscript. The Evidence Knowledge Graph schema, edge-type definitions, and class-level scoring procedure are available from the corresponding author upon reasonable request. External literature data were obtained from previously published studies cited in the manuscript.

## Data Availability

The MarketScan Medicare Supplemental claims data analyzed in the discovery stage are proprietary and licensed from Merative (formerly IBM Watson Health / Truven Health Analytics); the data use agreement does not permit redistribution of patient-level records. The Evidence KG schema, edge-type definitions, and the class-level scoring procedure described in Section III are available from the corresponding author upon reasonable request.

## Acknowledgment

This study was supported in part by the National Institute on Aging of the National Institutes of Health under Award Number R01AG080017.

The authors used OpenAI GPT-4o to assist with title and abstract screening, PICO element extraction, and effect-estimate extraction during the literature review described in Section IV. All GPT-4o outputs were treated as provisional and were verified by human reviewers against source articles before inclusion in the Evidence KG. The authors take full responsibility for the accuracy and integrity of the content of this manuscript.

